# Individuals with Prader-Willi Syndrome Experience Weight Loss and Moderate Side Effects with Semaglutide

**DOI:** 10.64898/2026.12.03.26369589

**Authors:** Jacob Levy, Jackson Stone, David C Kaelber, Alex Lyford

## Abstract

**Background:** Prader-Willi syndrome (PWS) is a genetic disorder that causes life-threatening obesity through hyperphagia and a low resting metabolic rate. In PWS, hyperphagia is mainly caused by hypothalamic abnormalities and hormonal imbalances. Managing body weight is a constant struggle in PWS, and there is no gold standard treatment that is used in practice.

**Methods:** We used de-identified electronic health records aggregated in the TriNetX research network to conduct a retrospective analysis. To assess the efficacy of semaglutide in PWS, we constructed a linear mixed-effects model predicting Body Mass Index (BMI) as a function of age, time since initial semaglutide prescription, sex, and the presence of diabetes. To assess the safety of semaglutide in PWS, we performed a survival analysis evaluating the risk of nausea, constipation, gallstones, gastroparesis, pancreatitis, and diarrhea over time.

**Results:** Among 904 individuals with PWS spread evenly across regions in the United States (50.22% male, average age 19.4 years, average BMI 31.9, 38.4% ever having diabetes), 120 of whom have BMI measurements during semaglutide use and 784 who do not. Our mixed-effects model predicts that males with PWS will gain 0.18 BMI points yearly after starting semaglutide treatment compared to a gain of 0.70 BMI points yearly for males without semaglutide. Females with PWS are predicted to lose 1.25 BMI points yearly after starting semaglutide treatment compared to a gain of 0.70 BMI points yearly for females without semaglutide. Our survival analysis showed no difference in the prevalence of gastroparesis or pancreatitis between semaglutide users and non-semaglutide users, and an increase in the prevalence of diarrhea, nausea, constipation, and gallstones among semaglutide users.

**Conclusion:** Semaglutide use was associated with weight loss and was generally well tolerated across individuals with PWS. This study highlights some clinical advantages of semaglutide use for individuals with PWS.

## 1 Introduction

Prader-Willi Syndrome (PWS) is a rare genetic disorder with an estimated prevalence of 1/10,000 - 1/30,000 and is characterized by hyperphagia and low metabolism, among other complications (1). While there is no single medication or treatment that can cure Prader-Willi syndrome (PWS), there exist treatment approaches that are used to manage its complications (1, 2). Given that obesity-related complications are the leading cause of morbidity and mortality among individuals with PWS, weight management programs and strategies are a vital aspect of a successful treatment plan for PWS (1, 3). Weight management programs are often comprised of several factors, including a low-calorie, well-balanced diet, regular exercise, and weight-loss medications (3). Currently, growth-hormone (GH) therapy is a leading medication for the management of body composition among individuals with PWS, as it demonstrates decreased percent body fat and increased lean body mass (4, 5). However, there are concerns regarding the safety of GH therapy use in individuals with PWS, including recent reports of sudden death in children with PWS undergoing GH therapy (6). Other approaches for managing the weight of individuals with PWS often include strict surveillance of access to food and management of diet and exercise, which can be extremely burdensome to caregivers (7). Therefore, there is still a demand for a safe, effective, and convenient weight loss treatment for individuals with PWS.

Formally discovered as potent hormones that stimulated insulin production around 1987, GLP-1s were immediately tagged as a potential treatment for diabetes (8). Discovered in gila monster venom, less degradable GLP-1 agonists such as exenatide began to be prescribed for diabetes and weight loss. In their brief history as an approved weight loss drug, GLP-1s have proven to be very effective for that purpose (9). Given that there has been an approved GLP-1 weight loss option available only since liraglutide was approved by the FDA in 2014, there is limited existing literature investigating its use among individuals with PWS (9). The first study examining GLP-1 use in individuals with PWS took place in 2011 and concluded that exenatide increases satiety and was well tolerated by individuals with PWS (10). Several studies have been conducted treating individuals with PWS with liraglutide, yielding mixed results. A 2022 study investigating liraglutide use for weight management in children and adolescents with PWS found no statistically significant change in BMI standard deviation score after 16 or 52 weeks of use, with mild to moderate gastrointestinal side effects being the most common adverse events (11). A 2021 systematic review found that 10 out of 23 GLP-1 users with PWS reported a decrease in BMI with no serious side effects, and improvement in satiety levels was also widely reported (12).

In 2015, Novo Nordisk introduced semaglutide, improving upon its liraglutide formula by strengthening liraglutide’s albumin-binding affinity and massively extending the half-life from 13 hours to 7 days (9, 13, 14). Few prospective studies, all with a limited number of participants, have explored using semaglutide to treat individuals with PWS (15–17). A study conducted in 2024 containing three individuals with PWS concluded that semaglutide led to weight reduction, appetite suppression, and minimal side effects (15). Another study conducted in 2024 containing four individuals with PWS concluded that semaglutide can be effective and safe for some individuals, encouraging the prescription of the drug (16). A general weight loss medication study conducted in 2021 found that individuals with PWS treated with a combination of drugs, including semaglutide and liraglutide, decreased their BMI and did not report any side effects (18). However, all three of these case studies mention the uncertainty in their results due to limited sample size and call for further, larger-scale research to be conducted.

We conducted a large-scale study investigating the weight-loss effects and side effects of semaglutide use in individuals with PWS to provide practice-changing information on the potential benefits and risks of prescribing semaglutide for individuals with PWS. The research questions addressed in this paper include:

1. Is semaglutide use in individuals with PWS associated with weight loss?
2. Are there significant side effects of semaglutide for individuals with PWS?

## 2 Methods

### 2.1 Data Source

We exported a dataset from the Research Network of the TriNetX platform on June 30th, 2026, containing electronic health records (EHR) from about 148 million individuals across 114 Health Care Organizations with records spanning from January 1, 1975, to June 29, 2026 (19). Given that the records in the data span three iterations of International Classification of Diseases (ICD) codes, mapping between ICD-8, ICD-9, and ICD-10 is performed using the US Centers for Medicare and Medicaid Services by General Equivalence Mappings (GEMs), plus custom algorithms and curation. The data spans diverse geographic regions, races, ages, ethnicities, insurance, and income groups. The TrinetX network contains HIPAA de-identified data and withholds access to protected health care information (20). Data are de-identified as per the standard definition in Section §164.514(a) of the Health Insurance Portability and Accountability Act Privacy Rule. The process by which the data is de-identified is attested through formal determination by a qualified expert as defined in Section §164.514(b) (1) of the HIPAA Privacy Rule. The formal determination by a qualified expert was refreshed in December 2020. Thus, IRB review was not required for this retrospective study.

### 2.2 Eligibility and Exclusion Criteria

Our population of interest includes individuals with at least one documented ICD-10 encounter diagnosis of PWS (Q87.11) (n=4358). To assess whether semaglutide in patients with PWS is associated with weight loss, we used a linear mixed-effects model to model individual BMIs (21). We only included individuals with sufficient BMI data—5 or more valid BMI measurements as part of the individual’s EHR. We excluded any BMI measurements in the individual’s EHR under 10 (<1% of individuals), as these are physiologically unreasonable and are likely a result of measurement error. We also filter out any individuals without a history of obesity (BMI measurement >30) as they are unlikely to be prescribed semaglutide for weight loss. Similarly, we removed any individuals who are younger than 10 or older than 50 for the time period that TriNetX contains their EHRs to minimize variation in weight associated with age. We further removed any BMI measurements exceeding 50, which are censored as a result of HIPAA de-identification compliance (occurring in approximately 5% of individuals). We discuss this limitation in subsequent sections. Thus far, we have 187 eligible individuals who have at least one recorded semaglutide prescription in their EHR and 717 eligible individuals without a semaglutide prescription. Finally, there are 67 individuals with a semaglutide prescription who do not have any recorded BMI measurements between their first semaglutide prescription and their date of discontinuation. These individuals still contribute data to the model before their first semaglutide prescription, but they lack BMI data during semaglutide use. Therefore, there are 187 - 67 = 120 individuals who have BMI measurements during semaglutide use and 717 + 67 = 784 patients who do not. After this filtering, we were left with 120 + 784 = 904 individuals with PWS that were included in our mixed-effects model (Figure 1). Lastly, we ensured we did not have any duplicate data points. BMI values are calculated as 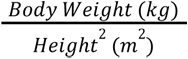 throughout this paper.

**Figure 1.**
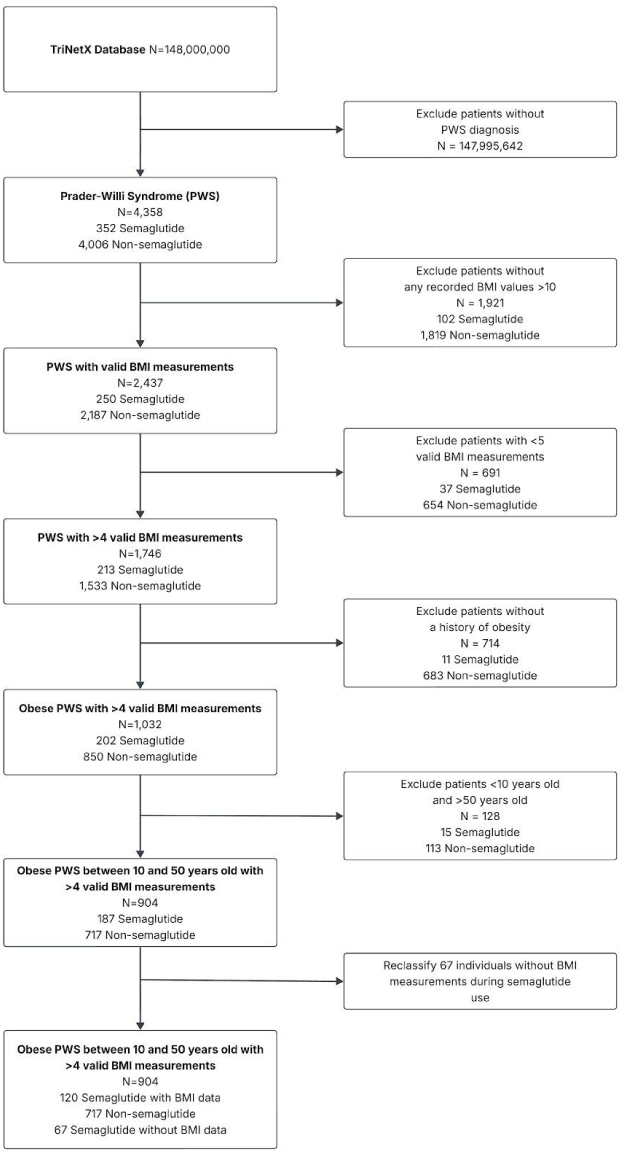
CONSORT diagram for the mixed-effects model cohort.

We use survival analysis to examine potential significant side effects of semaglutide on individuals with PWS. We performed a separate survival analysis for each of the most common semaglutide side effects—nausea, constipation, gallstones, gastroparesis, pancreatitis, and diarrhea—and in each analysis we compare a semaglutide cohort to a matched non-semaglutide cohort. Our non-semaglutide cohort was obtained by matching each individual in the semaglutide cohort with an individual of the same sex and age who had not been prescribed semaglutide. For our survival analysis, we aligned individual timelines by age—following the semaglutide individual and their non-semaglutide match from the age at which the individual taking semaglutide first received a prescription. Our cohorts for each survival analysis consist of individuals with PWS who do not have any ICD encounter diagnosis codes of the side effect in question for 2 years prior to their first semaglutide prescription (or the matched two-year period for individuals not prescribed semaglutide). The construction of the survival analysis cohorts is shown in Figure 2.

**Figure 2.**
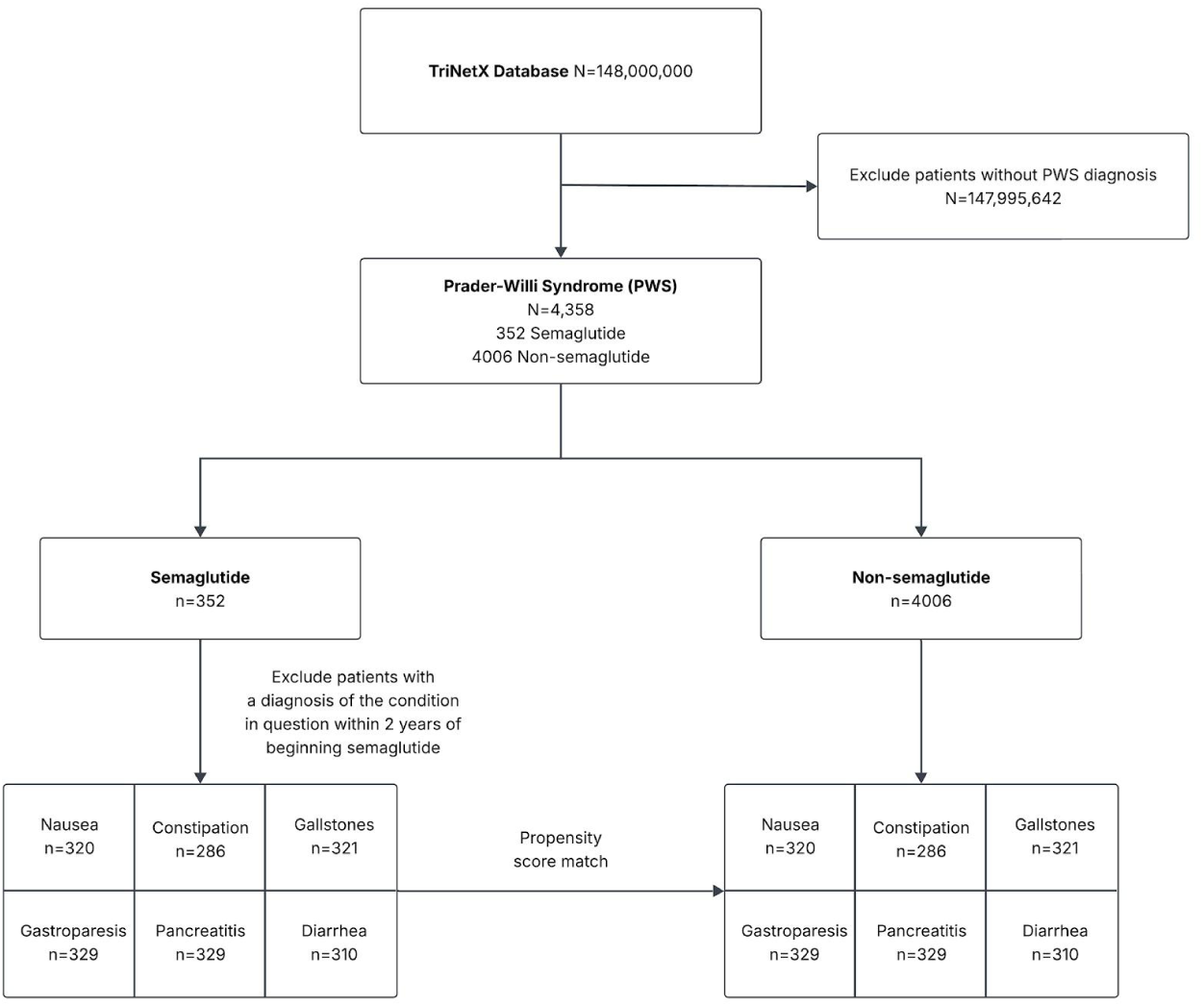
CONSORT diagram for the survival analysis cohorts.

### 2.3 Cohort Descriptions

The race distribution of individuals with a recorded PWS diagnosis is shown in Table 1.

**Table 1.**
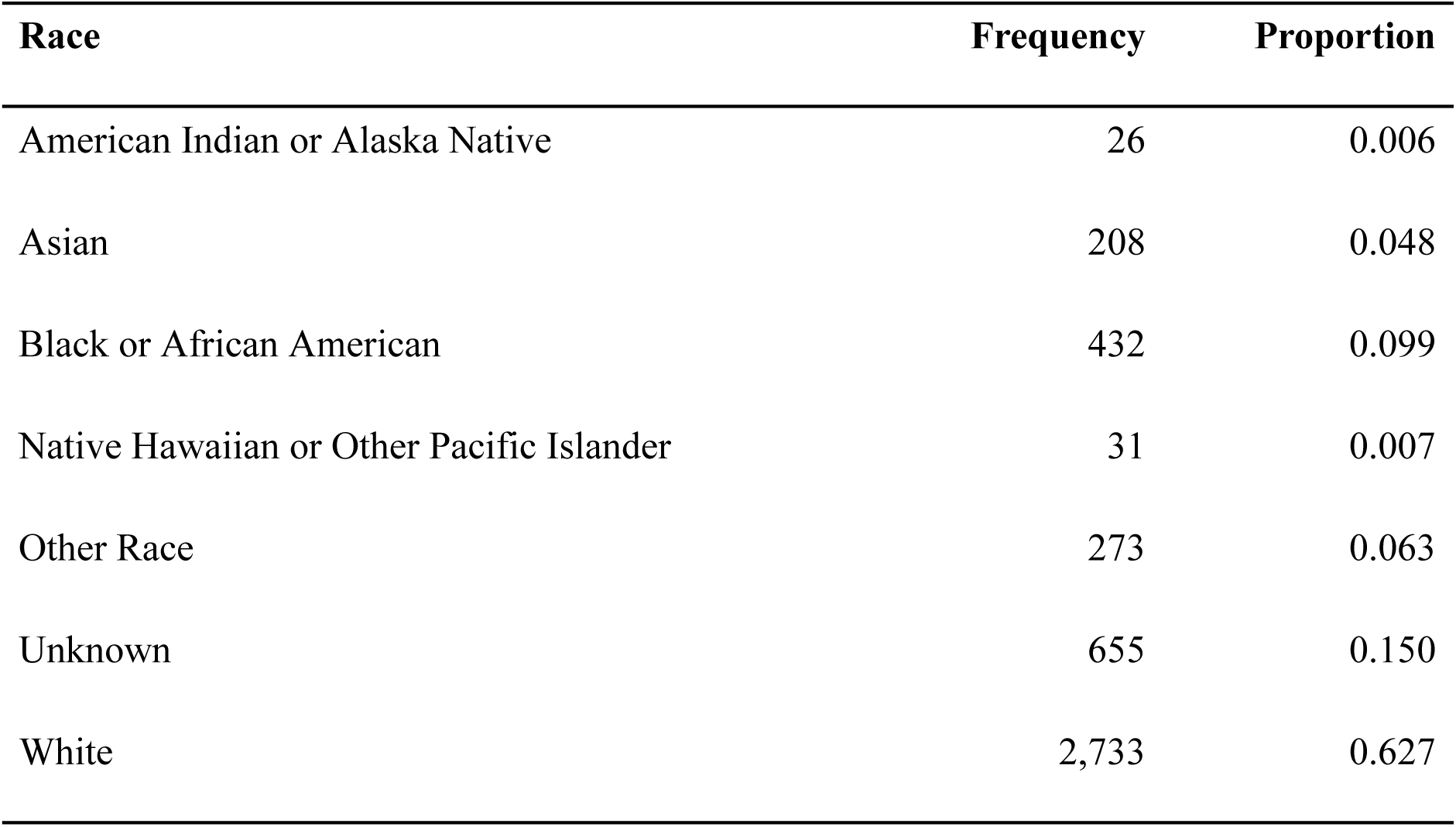
Race distribution of individuals with a recorded PWS diagnosis (n = 4,358).

### 2.4 Statistical Methodology

We ran a mixed-effects linear regression model with BMI as the response variable to answer RQ1. The full model is shown in Equation 1. The fixed effects include the age at the time of measurement, time from initial semaglutide prescription (0 if BMI measurement is not after semaglutide prescription), an interaction term between sex and time from initial prescription, and whether the individual had diabetes (based on any ICD encounter diagnosis code for diabetes) before their first semaglutide prescription. Sex and diabetes are included as controls. We also included the age of the individual as a random effect, accounting for differing relationships between age and BMI for each individual as well as differing estimated BMI at age 0. In order to control for the potential psychological effect of initial semaglutide use on BMI and to allow time for the potential chemical effects to unfold, we applied a 90-day lag when measuring the time since semaglutide initiation (22). Henceforth, when we refer to the time from semaglutide treatment, we are referring to the time that has elapsed after this 90-day offset. To account for the possibility of semaglutide discontinuation, we end a patient’s study if they haven’t received a new semaglutide prescription in the past 6 months. We further assessed our model for assumptions including linearity, normality, multicollinearity, and heteroscedasticity, with no assumptions violated. The results of these assumption assessments can be found in the supplemental materials.

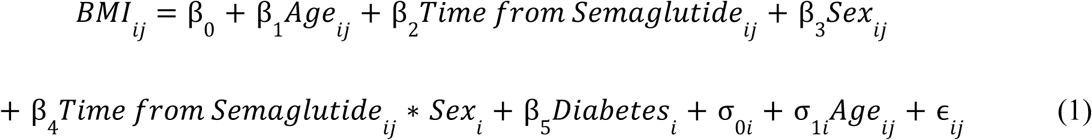

where *β* terms correspond to fixed effects, *σ* terms correspond to random effects, and *ij* represents the *j*th observation for the *i*th individual.

We also performed a Bayesian survival analysis to assess the risk of developing the most common known side effects of semaglutide—nausea, constipation, gallstones, gastroparesis, pancreatitis, and diarrhea (23, 24). It is especially important to consider adverse gastrointestinal side effects because gastrointestinal crisis is a main cause of death among individuals with PWS (25).

We used a Weibull distribution with Cox regression to model the time until onset of the given symptom in our survival analysis (24). We used a Metropolis algorithm to obtain posterior samples of the model parameters, and we ultimately want to perform inference on the hazard ratios, which indicate whether the instantaneous risk of developing the given symptom at a given time is higher in the semaglutide cohort or the non-semaglutide cohort (26). A hazard ratio over one corresponds to a higher risk in the semaglutide cohort, and a hazard ratio below one corresponds to a higher risk in the non-semaglutide cohort. A graph displaying 95% credible intervals for hazard ratios for each of the conditions can be found in the results section.

In this survival analysis, an individual in the non-semaglutide cohort is considered censored when their last encounter in the TriNetX dataset is observed. An individual in the semaglutide cohort is considered to be censored when we observe their last encounter or when a gap of at least 6 months in their prescription renewal history is observed. We assume that individuals with a large gap in their semaglutide renewal history have stopped taking the medication.

### 2.5 Sensitivity Analysis

As discussed in the statistical methodology section, for an individual prescribed semaglutide, we use a 90-day delay from the first semaglutide prescription until they are considered a semaglutide user. As part of our sensitivity analysis for our mixed-effects model, we considered delays at 0 days, 30 days, 90 days, and 180 days. The estimate for the *time-from-treatment* coefficient across different delays changed insignificantly. We also tested removing control variables, including diabetes and sex, which also led to insignificant changes in the *time-from-treatment* coefficient. Other coefficients behaved similarly, demonstrating low sensitivity to small changes in the model. The values of the coefficients in every model used in the sensitivity analysis can be found in the supplemental materials. Kaplan-Meier curves and hazard ratio intervals did not vary significantly with changes in the non-semaglutide cohort. The figures corresponding to this sensitivity analysis can be found in the supplemental materials.

## 3 Results

Table 2 shows the results of our mixed-effects regression model investigating how semaglutide affects weight loss in individuals with PWS. The baseline individual in this model is a female without diabetes. There were no significant differences in BMI between males and females after adjusting for diabetes (95% CI [-2.39, 0.95], p > 0.05), and individuals with diabetes had an estimated BMI 4.15 points higher (95% CI [2.42, 5.87], p < 0.001). The coefficient of the *Age* term represents the expected yearly increase in BMI for a one-year increase in age for any individual with PWS not currently taking semaglutide. Thus, individuals with PWS saw an average BMI increase of 0.70 (95% CI [0.63, 0.78], p < 0.0001) each year they were not taking semaglutide. The coefficient of the *Time from Semaglutide* term indicates the change in an individual’s yearly BMI trajectory after a semaglutide prescription, which was -1.95 (95% CI [-2.28, -1.62], p < 0.001). Thus, the year-by-year change in BMI for females taking semaglutide was estimated to be 0.70 - 1.95 = -1.25. Males still demonstrate a significant, but reduced, effect of semaglutide use, indicated by the *Time from Semaglutide*Sex = Male* interaction term. For males, the average change in yearly BMI trajectory was -1.95 + 1.43 = -0.52, yielding a year-by-year overall change in BMI of -0.52 + 0.70 = 0.18. Thus, both males and females saw a decrease from their pre-semaglutide yearly BMI trajectory. Furthermore, females saw a year-by-year decrease in their BMIs after taking semaglutide, on average.

**Table 2.**
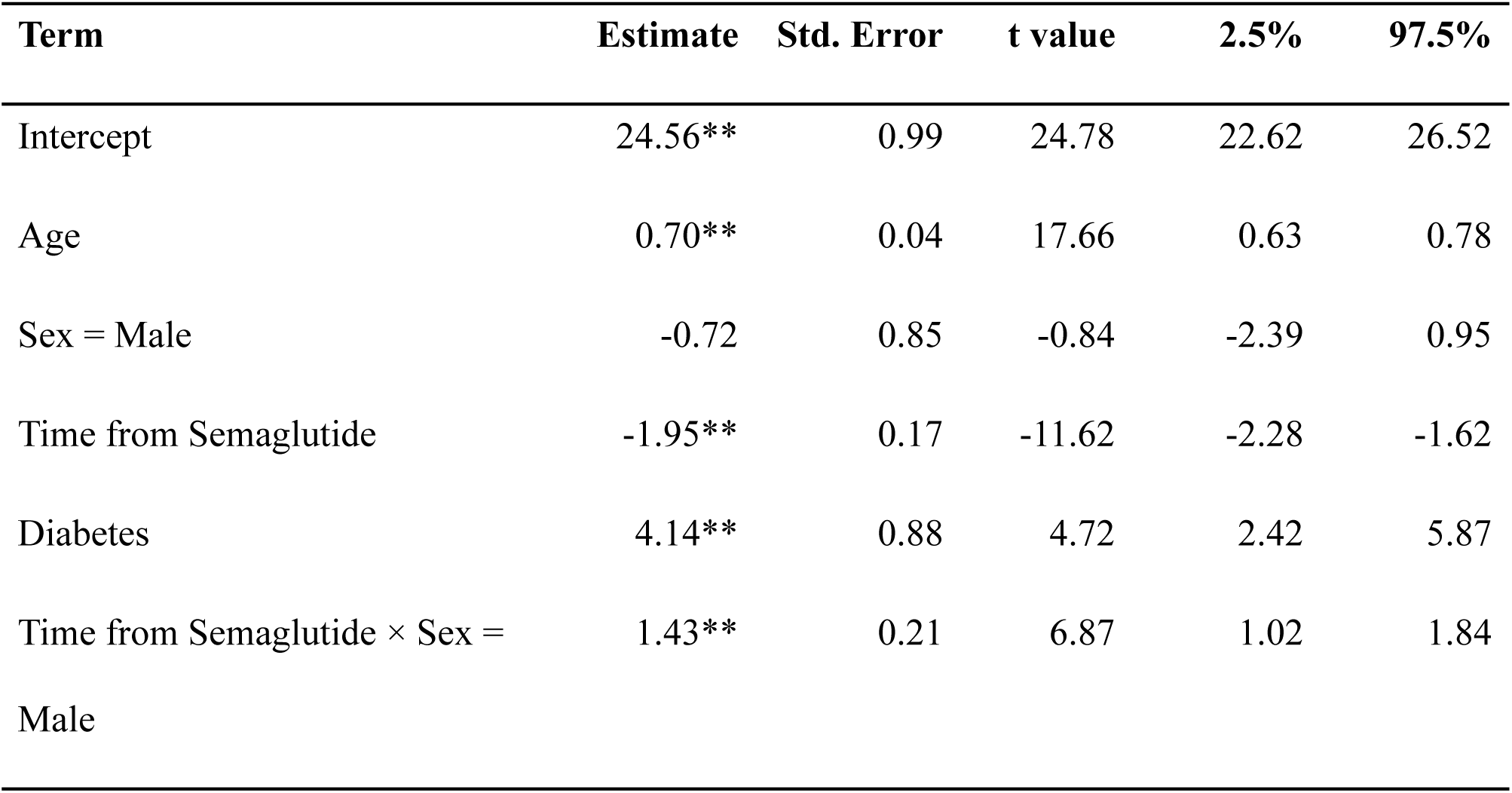
Estimates, standard errors, t-values, and confidence interval bounds of each parameter and interaction term in the mixed-effects model. Asterisks denote p-values less than 0.001.

| **Term** | **Estimate** | **Std. Error** | **t value** | **2.5%** | **97.5%** |
|---|---|---|---|---|---|
| Intercept | 24.56** | 0.99 | 24.78 | 22.62 | 26.52 |
| Age | 0.70** | 0.04 | 17.66 | 0.63 | 0.78 |
| Sex = Male | -0.72 | 0.85 | -0.84 | -2.39 | 0.95 |
| Time from Semaglutide | -1.95** | 0.17 | -11.62 | -2.28 | -1.62 |
| Diabetes | 4.14** | 0.88 | 4.72 | 2.42 | 5.87 |
| Time from Semaglutide × Sex = Male | 1.43** | 0.21 | 6.87 | 1.02 | 1.84 |

At the 95% credible level, there is no significantly increased risk of gastroparesis or pancreatitis associated with the use of semaglutide among individuals with PWS because the hazard ratio credible intervals for each of these conditions capture 1 (Figure 3). The increase in risk of diarrhea, constipation, gallstones, and nausea is statistically significant. Figure 4 shows the Kaplan-Meier survival curves for each of the six side effects of interest. In general, most side effects were uncommon. The survival curves are nearly identical between the semaglutide and non-semaglutide cohorts for constipation, gallstones, gastroparesis, and pancreatitis, while the semaglutide survival curves for diarrhea and nausea slightly deviate downward from the non-semaglutide curve, indicating a slight increase in risk of diarrhea and nausea. We ran posterior predictive checks for each of our models, shown in the supplementary materials.

**Figure 3.**
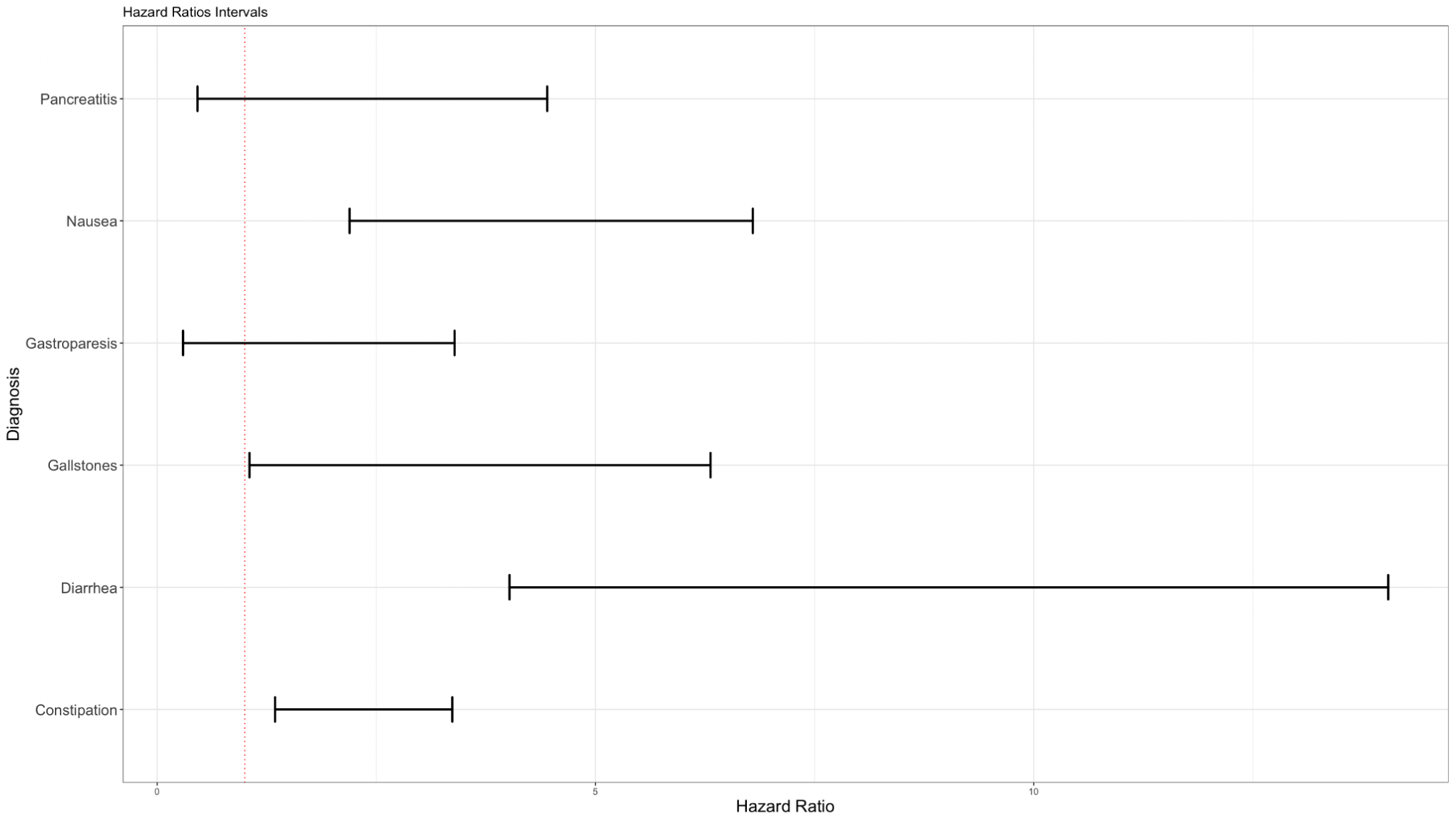
95% credible intervals for hazard ratios in the survival analysis model.

**Figure 4.**
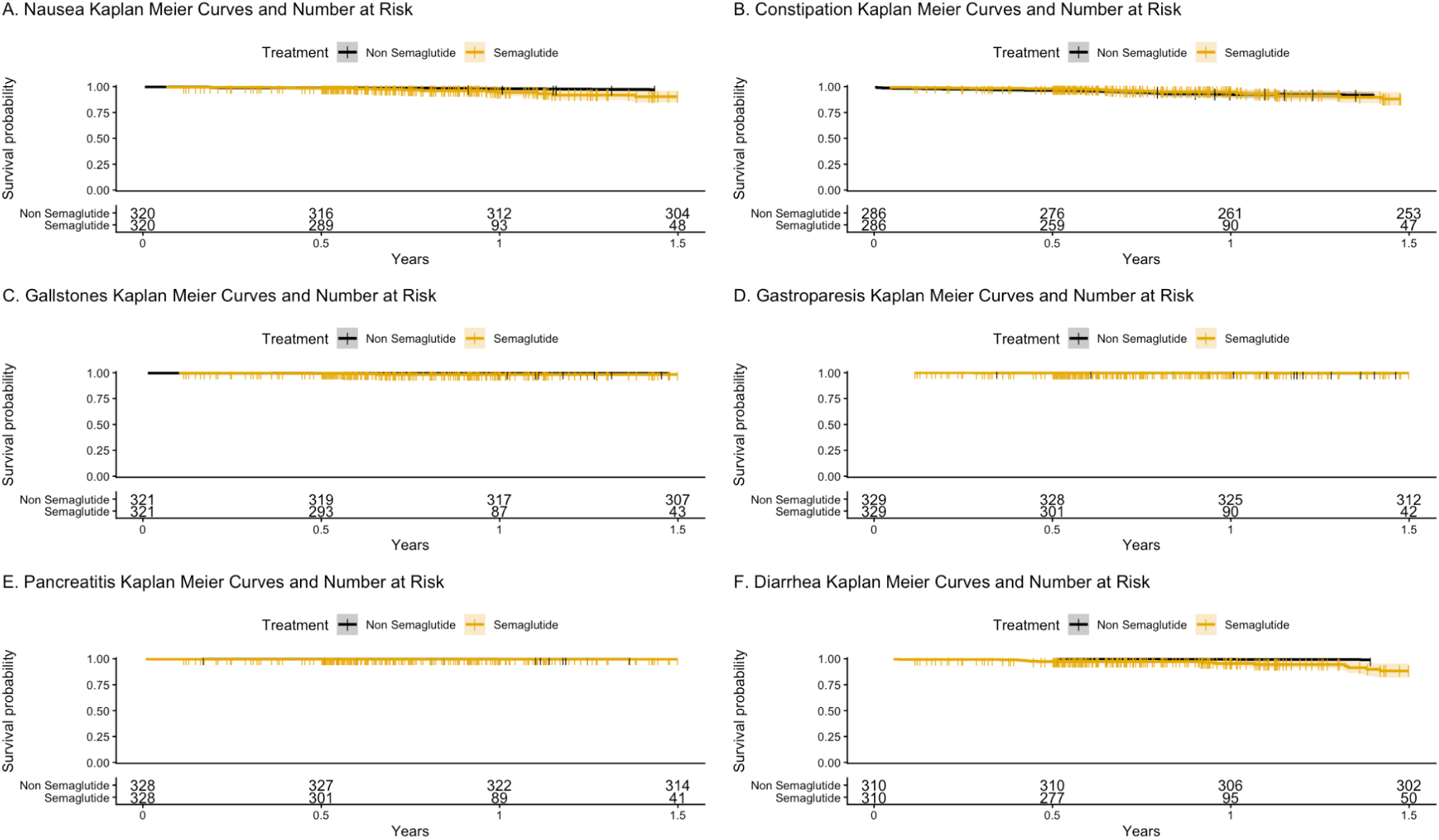
Kaplan-Meier survival curves for each condition tested. Numbers below the curves represent individuals at risk at each half-year.

## 4 Discussion

The results of this retrospective study suggest that semaglutide is associated with weight loss for individuals with PWS, with few adverse side effects. Semaglutide has been widely used for weight loss since it was approved by the FDA in 2017. Given the rarity of PWS and the relatively recent development and increasing use of semaglutide, research concerning its use among individuals with PWS remains limited and mainly consists of small-scale case studies, with many of these studies calling for larger-scale analyses.

Semaglutide ultimately helps reduce body weight by suppressing food intake, which is caused by several mechanisms, such as regulating hunger by binding to GLP-1 receptors in the hypothalamus, subduing the reward systems in the brain associated with food, and modulating ghrelin levels (15). With this in mind, along with the knowledge that ghrelin levels are inherently elevated in individuals with PWS and that there is significant hypothalamic abnormality among individuals with PWS, we deemed it appropriate to conduct this retrospective study examining the association between semaglutide use and weight loss in individuals with PWS.

The *time from semaglutide* coefficient in our mixed-effects regression model was statistically significant, which suggests that semaglutide is associated with slowing the typical upward trajectory of BMI over time in individuals with PWS. Many individuals with PWS experience progressive weight gain as they age, and our results suggest that semaglutide can help reduce and often reverse this trajectory.

As stated in the results section, we found no significant differences in the risk of gastroparesis and pancreatitis between PWS semaglutide users and PWS non-semaglutide users, and an increased risk of diarrhea, constipation, gallstones, and nausea for semaglutide users. Based on the previous studies done on the side effects of semaglutide, the increased risk of constipation, diarrhea, gallstones, and nausea is not surprising (23). Even so, the empirical Kaplan-Meier curves in Figure 4 show that this increased risk is minimal. While this is not a comprehensive list of all of the possible side effects of semaglutide, it is suggestive that the risks of semaglutide are no more severe among individuals with PWS. There is also evidence that suggests semaglutide can provide some relief from the constant hyperphagia that individuals with PWS experience. For example, in a study conducted in 2026 that sought to investigate the efficacy of semaglutide in 11 individuals with PWS, every individual in the study recorded lower scores on a hyperphagia questionnaire during semaglutide use than beforehand, and there was a statistically significant difference in the questionnaire scores before and after the beginning of semaglutide use (17).

Given that semaglutide can aid weight loss, is generally safe to use, and can provide relief from hyperphagia for individuals with PWS, we believe it is a legitimate drug to help individuals with PWS manage their weight and improve their quality of life.

Our study also has several strengths. First of all, while there have been several case studies investigating the efficacy and safety of semaglutide use among individuals with PWS, this study is on a significantly larger scale than any of the existing literature. Also, while there may be bias in which HCOs include their data in TriNetX, there is less potential for bias in a large-scale observational study like this than in small case studies. Individuals with PWS who opt into a case study that seeks to examine the efficacy of an experimental weight loss treatment are more likely to be driven and motivated to lose weight, which likely leads the treatment to appear more effective than it is. Our mixed effects model is an advantageous choice to analyze the effect of semaglutide on BMI because it allows us to incorporate the hierarchical nature of having repeated BMI measurements for individuals and account for the variation in timing of BMI measurements within and between individuals. Our survival analysis model is a strong choice as it allows us to utilize the temporal aspect of our data to our advantage. While logistic regression would require a binary response for diagnoses, our model lets us analyze risk over multiple years and not lose patterns with binary cutoffs.

This retrospective study has several limitations. First of all, TriNetX relies on structured data from EHRs and the accuracy and care put into them. It is important to keep in mind that data recorded on EHRs is intended for clinical use rather than research use, which can lead to less robust and detailed data than is ideal for research. Also, individuals may not visit a healthcare system with the diagnoses that we performed a survival analysis on, like constipation or diarrhea, which could lead to a form of non-response bias. Finally, in order for the data to be considered de-identified, BMI measurements over 50 are censored. As a result of this censoring, BMI reductions while the BMI is greater than 50 are not captured in the analysis. For example, if an individual has a BMI of 60 when they start semaglutide and their BMI drops to 50 during treatment, the analysis will not capture this change in BMI. We acknowledge that our model also will not capture cases when an individual’s BMI increases beyond 50 while on semaglutide, but given that BMIs tend to decrease while individuals with PWS are on semaglutide, we believe that the former case will be much more common. Therefore, we believe that this censoring causes the result of our mixed-effects model to be a conservative estimate for the efficacy of semaglutide in individuals with PWS. Given the nature of this study and the fact that treatment was not randomly assigned, causality cannot be determined. We have identified the following limitations in addition to the previously mentioned ones: Exposure to other GLP-1 receptor agonists in groups, the possibility of duplicate individuals, retrospective biases, the possibility of side effects being underreported if semaglutide was discontinued because of side effects, recall bias of side effects in the treatment group, inconsistency of height and weight measurement procedures between practices, and the heterogeneity of individuals with PWS.

Future research should investigate the association of semaglutide treatment with other common health complications among individuals with PWS, such as HbA1c levels, cardiovascular disease, and behavioral disorders like hyperphagia and impulsive tendencies. Also, a large-scale prospective randomized controlled trial should be conducted in order to find evidence of causation between semaglutide use and BMI changes. Finally, it would be helpful to track the body composition of individuals with PWS over the course of their semaglutide use to better assess metabolic changes that result from semaglutide use.

## 5 Conclusion

Our large-scale analysis of the efficacy of semaglutide on individuals with PWS suggests that semaglutide is able to control the upward trajectory of BMI over time while being well tolerated. Our mixed-effects model displayed an association between semaglutide treatment and a decrease in BMI relative to the natural trajectory of individuals with PWS. Furthermore, considering literature on natural side effects, our survival analysis demonstrated that semaglutide was relatively well-tolerated. Further temporal analysis is needed to address long-term effects; however, semaglutide is a promising new treatment for obesity in PWS.

## Data Availability

The datasets generated and/or analyzed during the current study are not publicly available due TriNetX data privacy policies, but are available from the corresponding author on reasonable request.

## 6 Declarations

### Human Ethics and Consent to Participate

Human Ethics and Consent to Participate declarations: not applicable

### Competing Interests

*The authors declare that the research was conducted in the absence of any commercial or financial relationships that could be construed as a potential conflict of interest*.

### Funding

The authors have no financial or commercial relationships that may pose a conflict of interest.

### Author Contributions

JL, JS, and AL performed all data analysis. JL, JS, DK, and AL wrote the manuscript.Supplementary Material

The Supplementary Material for this article is provided as a separate file and contains Supplementary Figure S1 (posterior predictive checks for the survival analysis models), Supplementary Figure S2 (mixed-effects model assumption assessment), and Supplementary Table S1 (sensitivity analysis coefficient estimates).

## Notes

### Competing Interest Statement

The authors have declared no competing interest.

### Author Declarations

Ethics committee/IRB of Middlebury College waived ethical approval for this work

