## Supplementary for "Individuals with Prader-Willi Syndrome Experience Weight Loss and Moderate Side Effects with Semaglutide"

### 1 Supplementary Figures

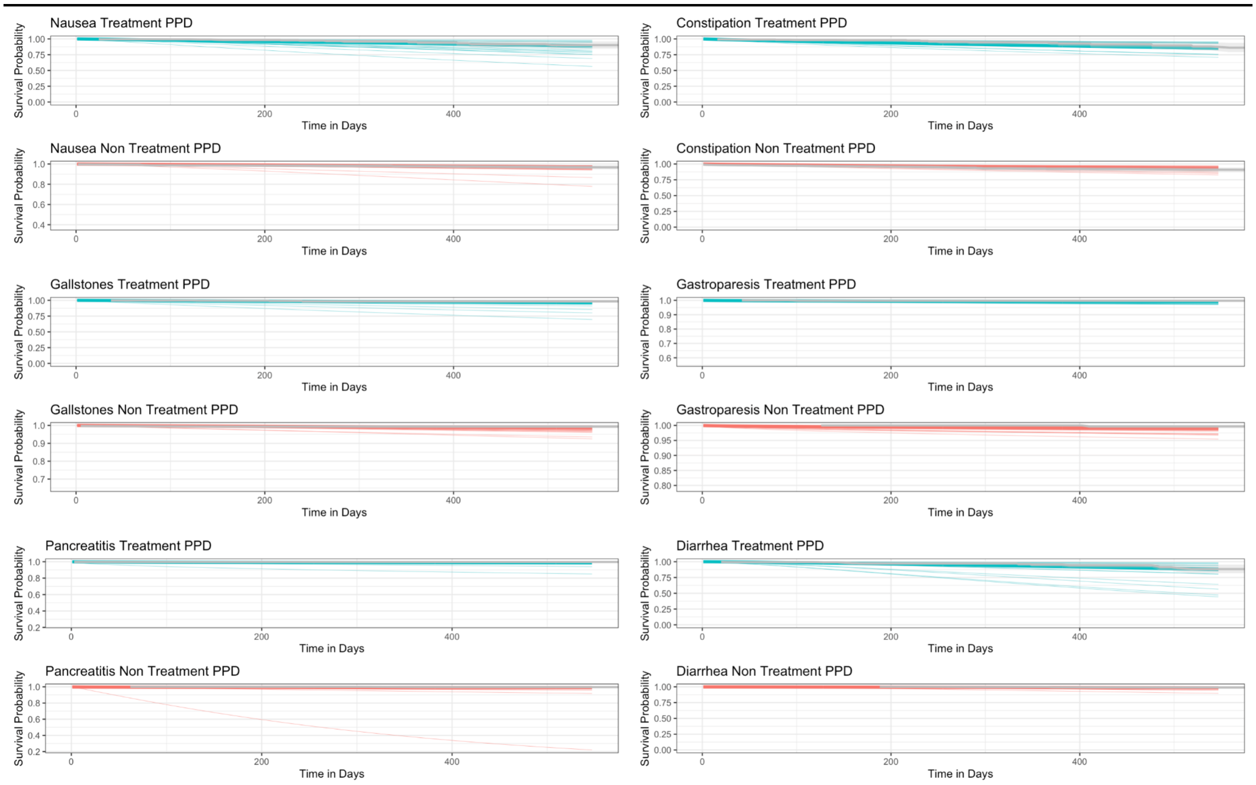


**Supplementary Figure S1.** Posterior predictive checks for the survival analysis models of each condition, shown separately for the semaglutide (treatment) and non-semaglutide (non-treatment) cohorts.

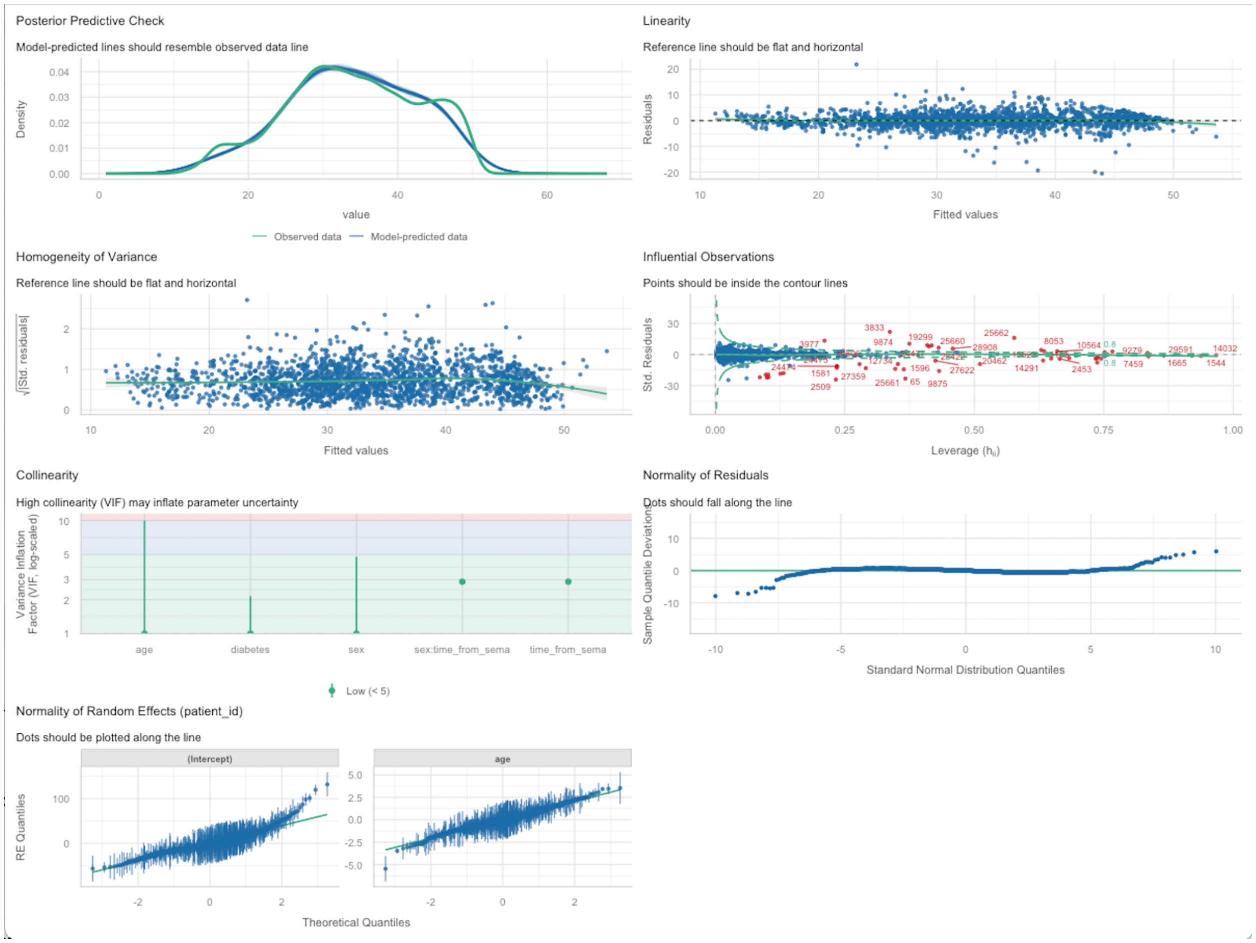


**Supplementary Figure S2.** Mixed-effects model assumptions assessment.

### 2 Supplementary Tables

**Supplementary Table S1.** Sensitivity analysis coefficient estimates for the mixed-effects model across semaglutide delay periods (0, 30, 90, and 180 days) and with the sex or diabetes control variable removed.

| Term | 0-day, standard | 30-day, standard | 90-day, standard | 180-day, standard | 90-day, sex removed | 90-day, diabetes removed |
| --- | ---: | ---: | ---: | ---: | ---: | ---: |
| Intercept | 24.524 | 24.53693 | 24.56288 | 24.59957 | 24.18917 | 26.16789 |
| Age | 0.70631 | 0.70546 | 0.70375 | 0.70146 | 0.70389 | 0.70664 |
| Sex = Male | -0.72563 | -0.72391 | -0.72002 | -0.71682 | — | -0.87093 |
| Time from Semaglutide | -1.77929 | -1.83707 | -1.95251 | -2.12269 | -1.95305 | -1.96238 |
| Diabetes | 4.13323 | 4.13779 | 4.14795 | 4.16274 | 4.17666 | — |
| Time from Semaglutide × Sex = Male | 1.22785 | 1.29423 | 1.43003 | 1.6121 | 1.43171 | 1.43267 |
