## Supplementary figures and images for "Individuals with Prader-Willi Syndrome Experience Weight Loss and Moderate Side Effects with Semaglutide"

### Figure 1

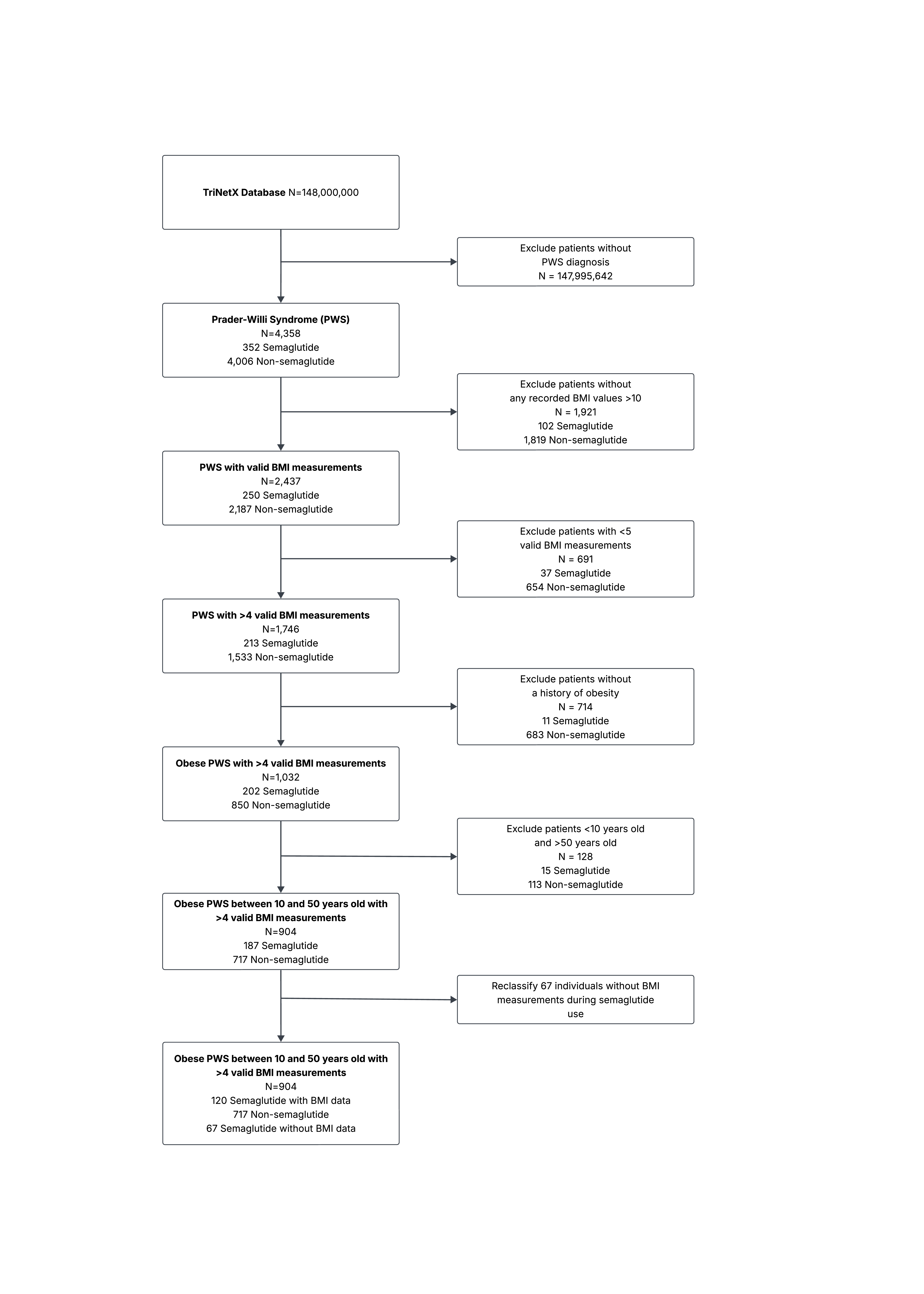

### Figure 2

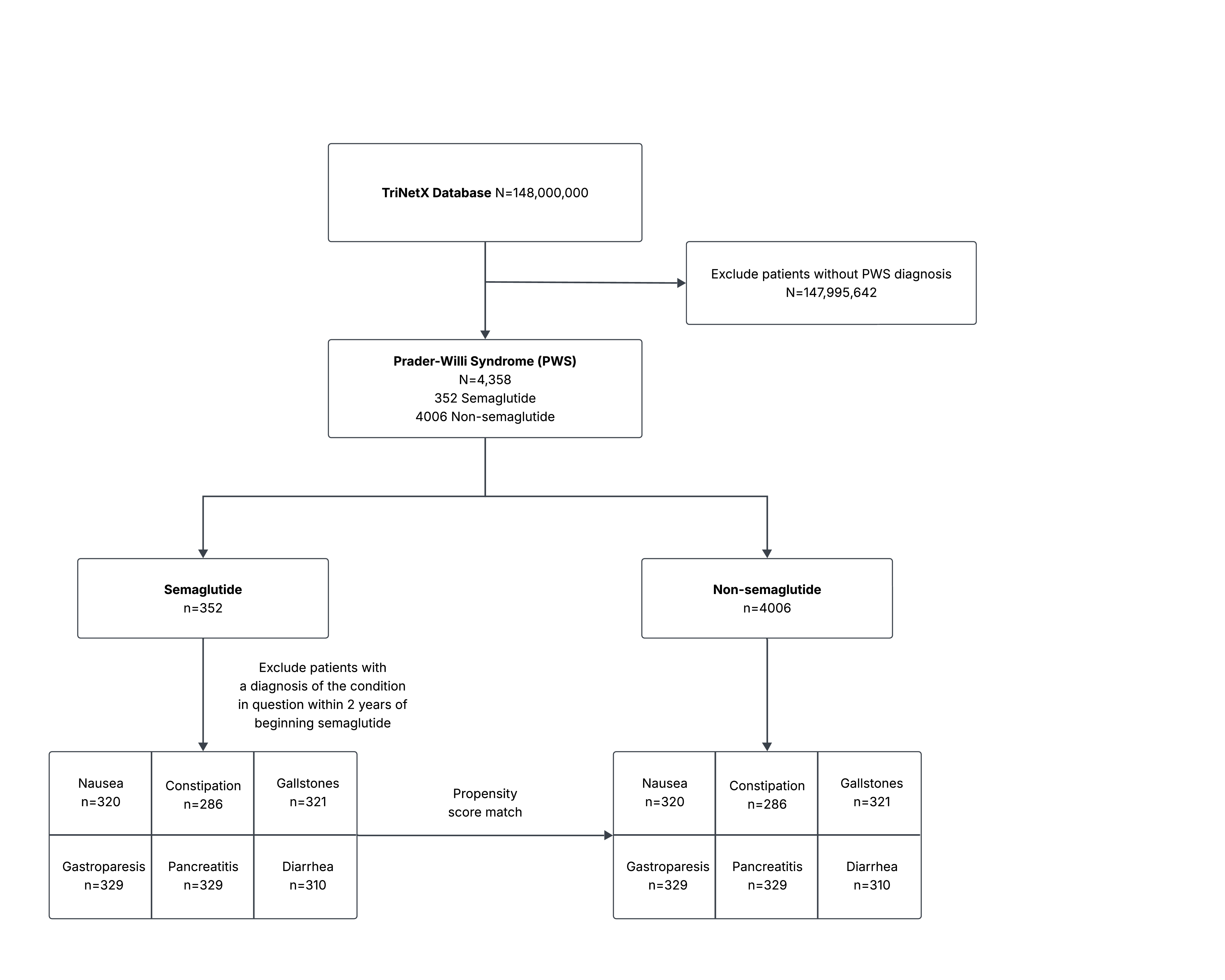

### Figure 3

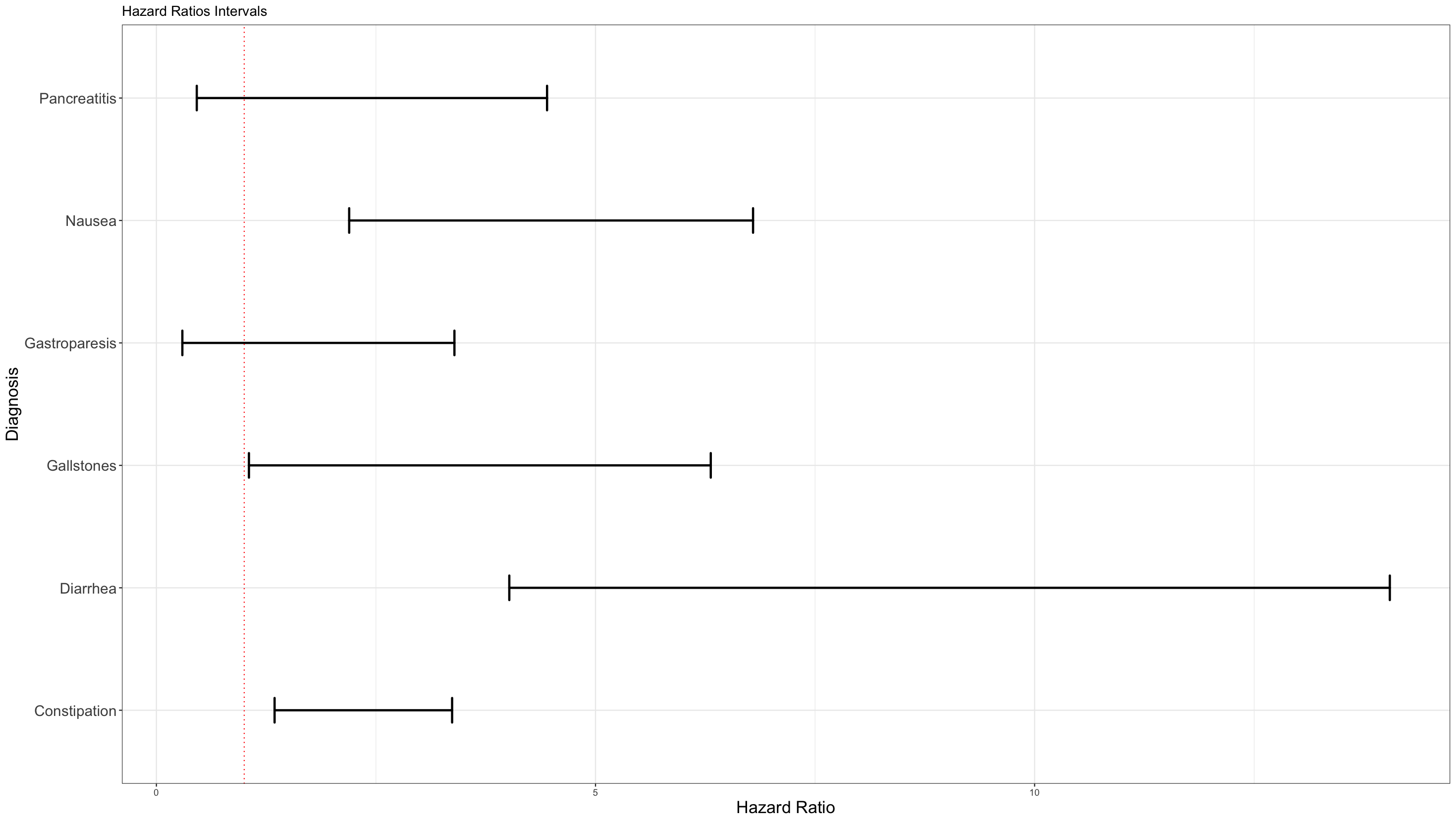

### Figure 4

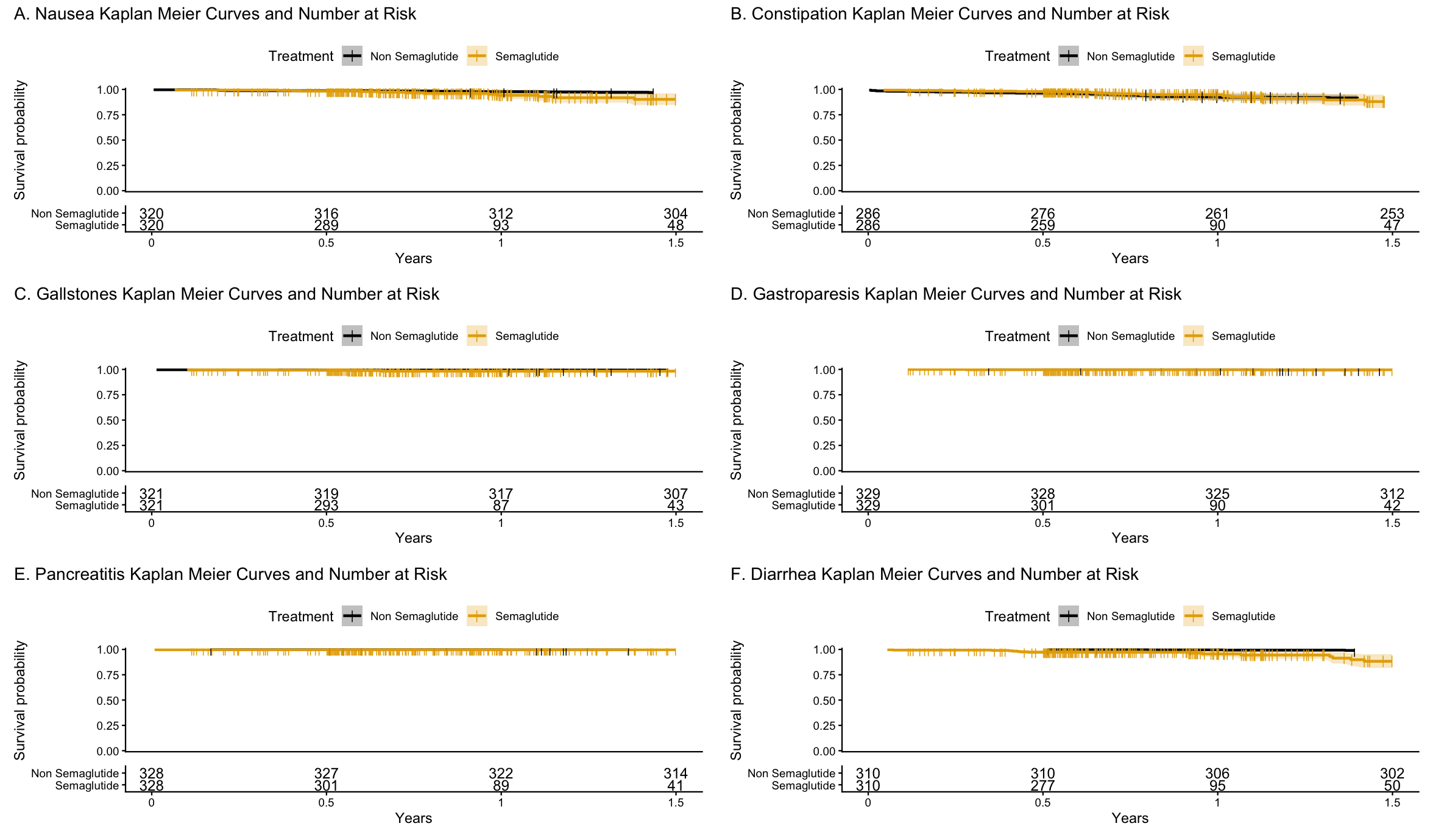

### Supplementary Figure S1

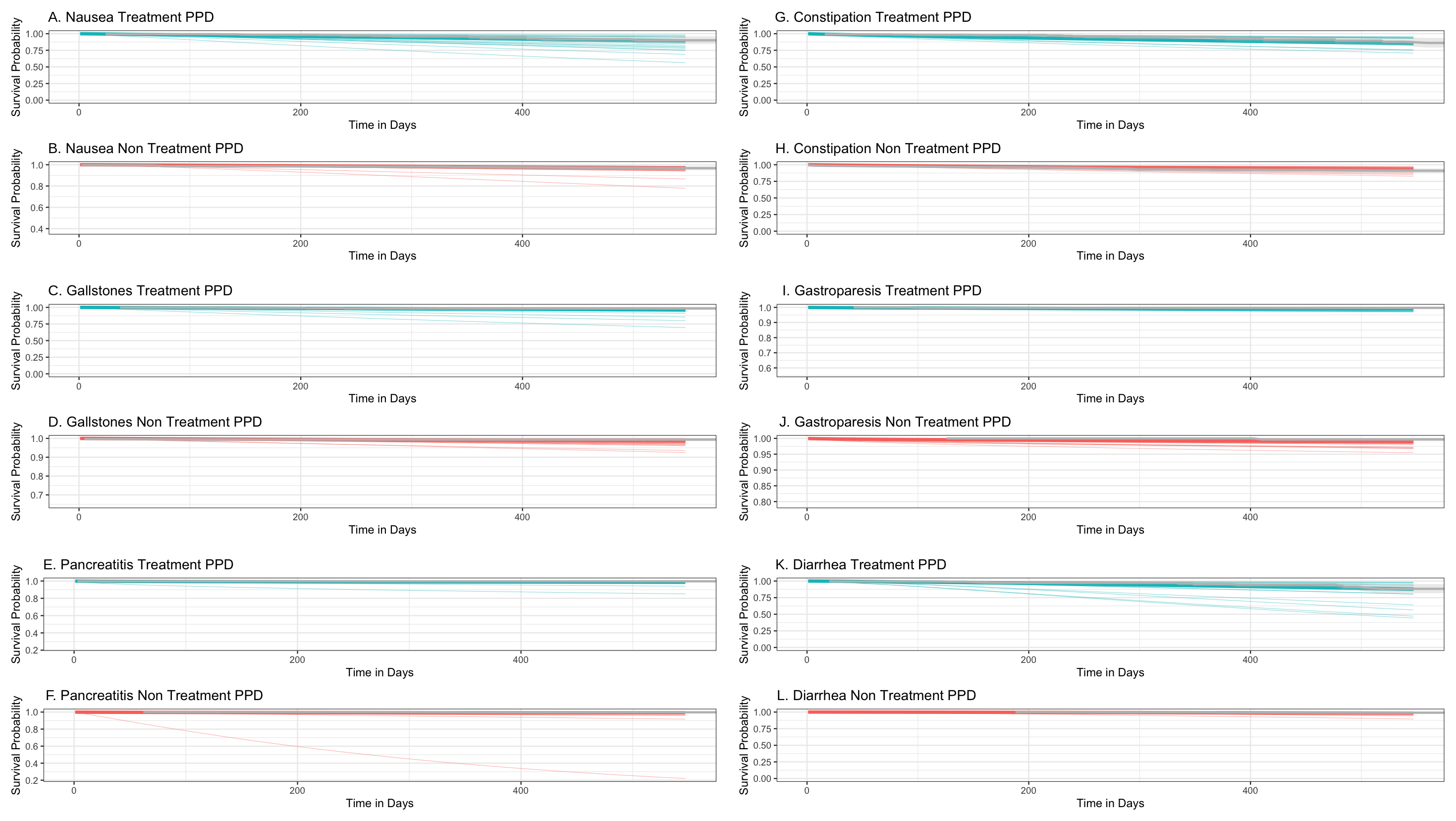

### Supplementary Figure S2

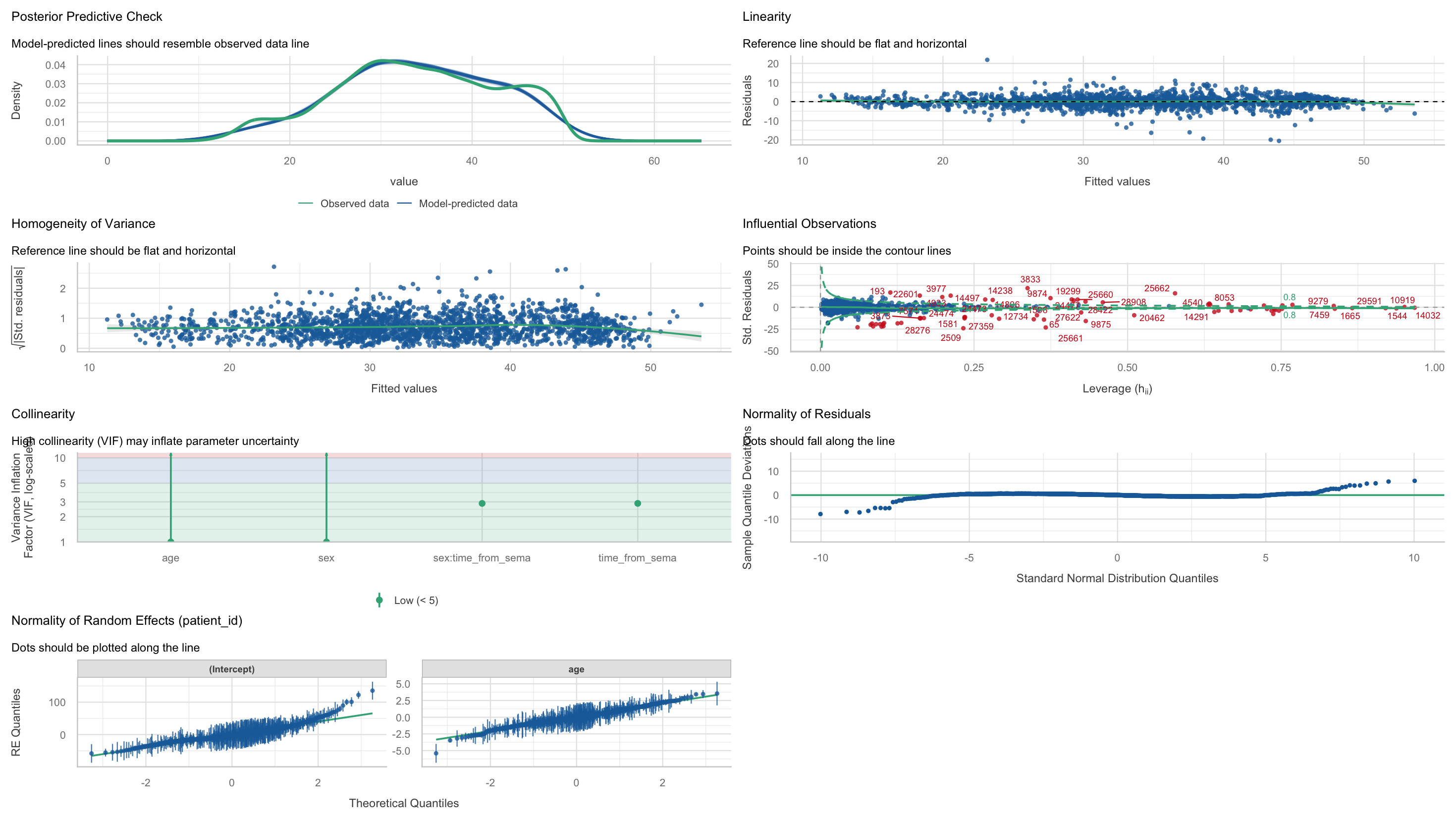

### Table 1

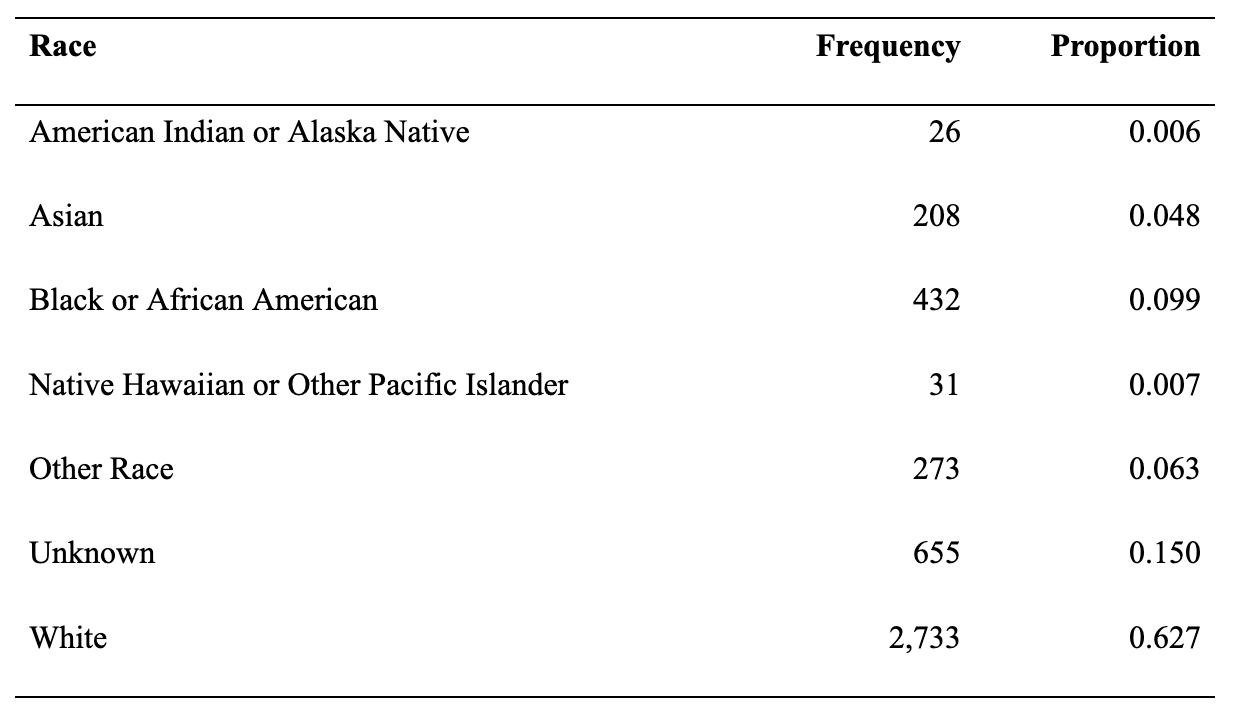

### Table 2

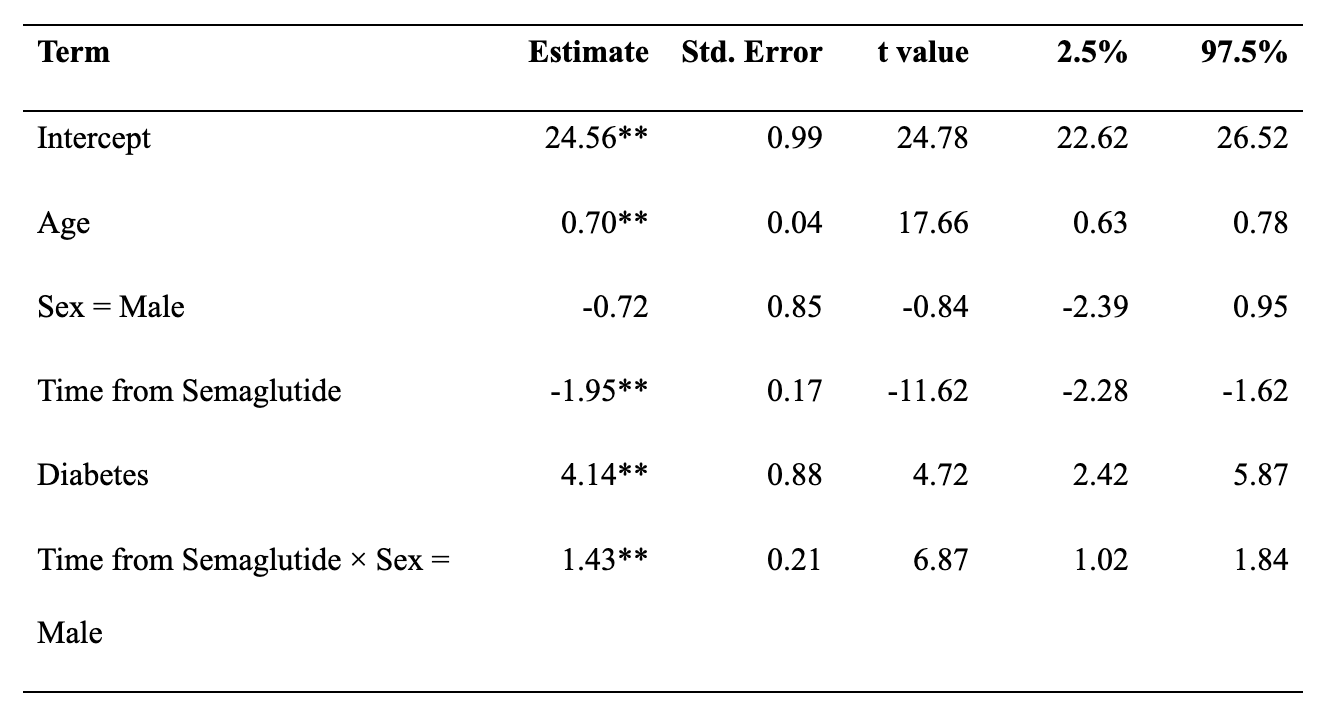
